# Troponin Elevations as Predictors of CMR-Detected Myocardial Remodeling in Patients with Muscular Dystrophies: Unveiling Sex Differences

**DOI:** 10.64898/2026.12.02.26367983

**Authors:** Edyta Blaszczyk, Jan Gröschel, Richard Hickstein, Leonhard Grassow, Johanna Kuhnt, Darian Steven Viezzer, Halil Noyan, Josephine Kermer, Karl-Philipp Kunze, Michaela Schmidt, Allan S Jaffe, Jeanette Schulz-Menger

## Abstract

**Background:** High-sensitivity troponin T(hs-cTnT) and I(hs-cTnI) are sensitive biomarkers for myocardial injury. They may also be elevated in other conditions.

Muscular dystrophies (MD) are diseases of the skeletal muscles affecting other organs making the interpretation of troponins challenging.

This study assesses the relationship between troponins, heart rhythm and myocardial injury as assessed by Cardiac Magnetic Resonance (CMR) in patients with MD.

**Methods:** Prospectively enrolled patients with MD (n=50) underwent comprehensive cardiac evaluation including: ECG, 24-hour-holter, troponins as well as CMR for myocardial tissue differentiation.

**Results:** Hs-cTnT was increasd in 34/50 (68%) and hs-cTnI in 4/50 (8.0%) patients. Patients with hs-cTnT elevation showed more focal fibrosis (p=0.004), reduced global longitudinal-(GLS), p=0.034 and circumferential-(CS), p=0.036 strain. ECG changes were associated with hs-cTnT elevation (p=0.031).

Sex differences were identified with men having more focal fibrosis (p = 0.023), higher hs-cTnT (p = 0.013) and females higher mapping values but within the normal range. Four patients (4/50, 8.0%, 3/4 males) had on top elevated hs-cTnI. They showed more extensive fibrosis, abnormal mapping values, fat infiltration (3/4) and heart rhythm abnormalities.

**Conclusions:** In patients with MD, troponin elevation should not be regarded solely as a consequence of skeletal muscle disease. To our knowledge, this is the first study to report an association between troponins and more adverse cardiac phenotype on CMR.

These findings support an integrated biomarker approach to cardiac assessment in MD, in which troponin abnormalities may serve as a trigger for CMR phenotyping, rather than being interpreted in isolation.

**Graphical abstract:** 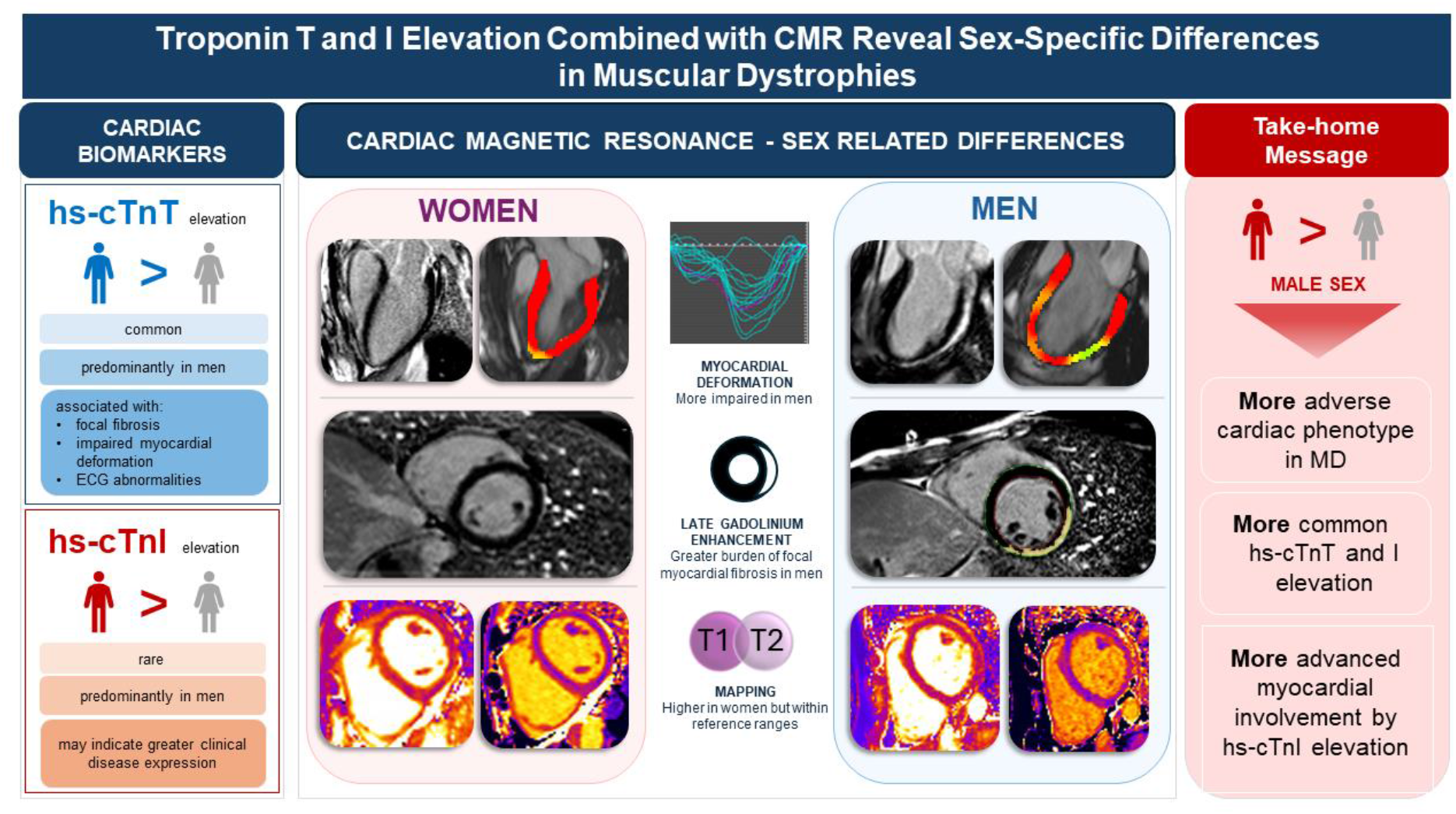

**Clinical perspective:** In everyday clinical practice, elevated cardiac troponin (cTn) levels of unclear etiology are relatively common and frequently pose diagnostic challenges regarding their underlying pathophysiological origin. Patients with muscular dystrophies (MD) represent a particularly relevant population, as cTn elevation is common. In these patients, elevated cTn may reflect myocardial involvement rather than skeletal muscle pathology alone, without necessarily indicating an acute cardiac condition such as myocardial infarction or myocarditis.

Elevated high-sensitivity troponin T (hs-cTnT) in MD is associated with an adverse cardiac phenotype on cardiovascular magnetic resonance (CMR), whereas concomitant high-sensitivity troponin I (hs-cTnI) elevation may indicate more advanced myocardial involvement. These observations underscore the complementary diagnostic value of both biomarkers in assessing cardiac involvement.

The combined assessment of hs-cTnT, hs-cTnI, and CMR revealed important clinical and sex-related differences, with a greater prevalence of structural myocardial abnormalities in men, contrasted with higher, yet physiologically normal, mapping values in women.

From a clinical perspective, an early CMR-based diagnostic approach in patients with unexplained troponin elevation may facilitate the identification of underlying myocardial involvement and help refine indications for invasive coronary angiography. Such a multimodal diagnostic strategy may therefore have implications for clinical decision-making and healthcare resource utilization.

Overall, cardiac assessment in patients with MD and abnormal troponin levels should include comprehensive CMR-based phenotyping rather than relying on isolated interpretation of biomarker concentrations. Considering sex-related differences may further improve diagnostic interpretation and contribute to more individualized cardiovascular risk assessment in this clinically challenging patient population.

## Introduction

Muscular dystrophies (MDs) are autosomal dominant or recessive, multisystemic disorders characterized by skeletal muscle weakness. They may be associated with abnormalities in other organs. Cardiac involvement varies depending on the underlying MD and may include myocardial inflammation, heart failure, dilated or hypertrophic cardiomyopathy, ventricular arrhythmias, or atrioventricular blocks ^1^.

Both cardiac troponins T and I (cTnT and cTnI), are used to detect acute myocardial injury as part of the diagnostic approach for acute cardiac events like myocardial infarction (MI) and some instances of myocarditis and acute stroke. In these conditions, the markers typically exhibit a dynamic pattern over time, often changing within minutes to hours. The pivotal role of cardiac troponins in the diagnosis of myocardial infarction ant the importance of assay- and laboratory-specific interpretation of troponin concentrations have been further underscored in the Fifth Universal Definition of myocardial Infarction^2,3^. Chronic disorders, such as chronic kidney disease, hypertension, heart failure, injury due to chemotherapeutic agents and infiltrative cardiomyopathies usually present unchanging but elevated troponin levels ^4–6^. Although these elevations invariably presage an adverse prognosis, the mechanisms of troponin release are less clear ^6–8^.

Cardiac troponins, and particularly cTnT are often also elevated in patients with chronic skeletal muscle disease, even in the absence of overt cardiac involvement. This phenomenon - commonly attributed to hs-cTnT (high-sensitivity cardiac TnT) release from diseased skeletal muscle rather than the myocardium ^9–12^ - has also been observed in immune checkpoint inhibitor-associated myocarditis/myositis (10). Not surprisingly, perhaps, hscTnI often is not increased. Cardiovascular magnetic resonance (CMR) has the unique capability to identify inflammation and diffuse, as well as, focal fibrotic myocardial changes and may thus be used to investigate the underlying cause for troponin elevations. Using a combination of different sequences, although less sensitive because of the need for the presence of confluent disease ^13^, CMR is often able to distinguish between different causal etiologies of cTn elevation, including acute infarction, myocarditis, and other primary and secondary cardiomyopathies ^14,15^.

This study aimed to assess the relationship between elevated troponins and CMR findings in patients with MD, with a particular focus on their association with diffuse and focal myocardial tissue injury, inflammation (CMR) and heart rhythm abnormalities.

## Methods

### Participants and Clinical Assessment

Patients with genetically confirmed MDs were screened (N=63). Clinical cardiac evaluation was carried out in an outpatient department by physical examination, standard 12-lead ECG, 24-hour Holter monitoring and CMR. ECG abnormalities were considered positive if they met the Groh criteria which predict mortality due to arrythmias in patients with Myotonic Dystrophy Type 1 (DM1) (14). The criteria include absence of sinus rhythm, PR interval ≥240 ms, QRS duration ≥120 ms, T-wave inversion, fascicular or bundle blocks, second- or third-degree atrioventricular blocks, supraventricular and/or sustained or non-sustained ventricular tachycardias, ventricular extrasystole burden >500/24h ^16^.

Laboratory assessment included serum creatinine kinase (CK), hs-cTnT (assay: Roche Elecsys, Gen 5; 99th percentile upper reference limit =10ng/l for women and 15ng/L for men ^17^ with 10% coefficient of variation precision of 13ng/l and a limit of detection of 5 ng/l). For hs-cTnI (assay: Siemens Dimension EXL High-Sensitivity Troponin I, the upper reference limit =<81 ng/l, per Labor Berlin, Sankt Gertrauden-Krankenhaus GmbH, Institut für Laboratoriumsmedizin); NT-proBNP was measured with the Roche Elecsys assay. Upper reference limits were based on sex and age specific ranges ng/ml ^18–20^.

Primary analyses compared patients with positive and negative hs-cTnT status. In addition, sex-stratified subgroup analyses were performed to investigate sex-specific associations and to explore potential sex-specific differences.

The study was approved by the institutional review board of the institution and the Declaration of Helsinki. All subjects gave their written, informed consent.

### Cardiovascular Magnetic Resonance

Images were acquired using a 1.5 T MR-scanner (Avanto^fit^, Siemens Healthineers AG, Forchheim, Germany). Cine imaging was performed applying a balanced steady-state free precession (bSSFP) sequence in short-(SAX) and long-(LAX) axis views covering the left-(LV) and right-(RV) ventricle for SAX and LAX (4 chamber view(ch), 3ch, 2ch and one LAX view for the RV); all with a resolution of 1.8 mm x 1.8 mm x 6 mm and SAX without gap. For myocardial tissue differentiation, parametric T1- and T2-mapping and focal fibrosis imaging (Late Gadolinium Enhancement, LGE) were applied.

T1- and T2-mapping was performed in basal, midventricular and apical slices as described previously ^7,21^. Motion-corrected T1-mapping based on the Modified Look-Locker Inversion Recovery (MOLLI) technique using a 5-(3)-3 pattern was performed before and 15 minutes after contrast media application in addition to the three SAX slices and 4ch slice position with a slice thickness of 6.0mm ^7^.

Motion-corrected T2-mapping based on a fast-low angle shot (FLASH) gradient echo sequence in the same locations as the T1-mapping was acquired using T2 preparation times of 0.30ms and 55ms, and a slice thickness of 6.0 mm ^22^.

LGE imaging was performed using a phase sensitive inversion recovery sequence (PSIR) in the same slice position as cine imaging (4Ch, 3Ch and 2Ch view) as well as full coverage of the LV in a SAX package. Furthermore, focal fibrosis and fat imaging were also assessed in 3D LGE water-fat technique using an inversion recovery prepared, spoiled gradient-echo research sequence with two-point Dixon encoding and non-rigid motion corrected iterative SENSE reconstruction. Acquisition was ECG-gated and acquired in free-breathing with transversal orientation and a resolution of 1.3 mm x 1.3 mm x 1.3 mm ^23^. All LGE images were acquired after a contrast media bolus of 0.2 mmol/kg Gadoteridol (Bracco Imaging Deutschland GmbH). For LGE quantification, we used a previously published protocol with a threshold of 6 standard deviations (SD)^24^.

### CMR Postprocessing

Image analysis was performed using cvi42 version 5.11.4 (Circle Cardiovascular Imaging Inc., Calgary, Canada) in a core-laboratory.

SAX cine images were used to assess LV volumes, -mass and -function by contouring endo- and epicardial borders (with papillary muscles included as part of LV-mass) at the end of systolic and diastolic phases ^25^. Atrial area, volumes and function was assessed using LAX 4ch and 2ch cine images. Deformation assessment was carried out for global-longitudinal, radial and circumferential strains (GLS, GRS and GCS, respectively) using feature tracking. The strain post-processing procedure has been described previously ^26^.

T1 and T2 values were quantified after a qualitative assessment and exclusion of segments with artifacts, caused for example by susceptibility effects, unintended thoracic motion or failed motion correction and 5% offset. Quantitative mapping analyses were performed according to the American Heart Association (AHA) segment model i.e. per segment and slice.

To minimize a potential confounding effect of fibrosis on T1 and T2 mapping measurements, segments with focal macroscopic abnormalities were excluded from the analysis.

Visual assessment of LGE images was performed by two independent, experienced readers (Level III). Presence, number and location of focal scars was analyzed ^25^. LGE patterns were considered ischemic if focal fibrosis was located subendocardial or transmural, matching a coronary distribution. Subepicardial and intramyocardial scars were regarded as non-ischemic. Fat analysis was based on the visual assessment in the 3D LGE water-fat imaging.

### Statistical analysis

Normal distribution was assessed using the Kolmogorov-Smirnov test. Results are shown as mean ± standard deviation where applicable. For group comparisons Mann–Whitney U-test, was performed. A p-value <0.05 was considered as statistically significant. Correlation analyses were performed using the Pearson or Spearman rank correlation coefficients as appropriate. To assess intra- and interobserver reproducibility, 10 randomly selected cases were analyzed twice. The statistical analysis was performed using IBM®SPSS® Statistics 29 (IBM Corp., USA).

## Results

### Clinical evaluation

A total of N=63 patients with genetically confirmed MD were screened for this study. Due to atrial fibrillation, presence of devices and non-diagnostic CMR image quality due to motion-, respiratory-, and other artifacts precluding complete image interpretation, 13 patients were excluded. The final data set consisted of N=50 patients aged 44 ± 12 years, predominantly male N=29/50 (58%). In two patients fat images were not available. Two patients received no contrast media. None of the patients had a history of myocardial infarction and all patients had negative history for other forms of ischemic and/or non-ischemic heart disease.

ECG and 24-hour-holter monitoring revealed the above-mentioned significant abnormalities in 13/50 (26%) and 11/49(22%) respectively.

None of the patients reported chest pain or dyspnea; however, all were either immobile or had limited mobility, which may restrict clinical assessment of exertional symptoms.

### CMR general results

Reduced LV ejection fraction was present in 6 (12.2%) patients. Only one patient had a impaired RV systolic function. Left ventricle fat infiltration was present in 11/48 (22%) and focal fibrosis in 19/48 (38%) patients. LGE showed non-ischemic patterns for all assessed patients. The presence of fibrosis was not significantly associated with serum CK (p=0.153) or CK-MB (p=0.153), or NT-proBNP level (p=0.817).

### Troponin-T positive vs. Troponin-T negative patients

Elevated hs-cTnT levels were detected in 34/50 (68%) patients, of whom 23/34 (67.6%) were males.

Elevated troponin T-levels were associated with the presence of focal fibrosis: 17/34(50%) hs-cTnT(+) vs 2/16(12.5%) hs-cTnT(-),p = 0.004, while fat infiltration did not differ significantly between the hs-cTnT(+) and hs-cTnT(-)-groups,p = 0.828.

Patients with increased hs-cTnT had reduced GLS: -16.22 % ± 3.0 hs-cTnT(+) vs -17.62 % ± 2.2 hs-cTnT(-), p=0.034 and CS: -14.92% ± 2.4 hs-cTnT(+) vs -16.37% ± 2.5 hs-cTnT(-), p=0.036. There were no significant differences in LV function 58.49 % ± 6.9 hs-cTnT(+) vs 61.86 % ± 3.2 hs-cTnT(-), p=0.110; RV function 55.80 % ± 5.9 hs-cTnT(+) vs 56.85 % ± 5.6 hs-cTnT(-), p=0.486) and LV mass-index 48.11 ± 12.96 g/cm hs-cTnT(+) vs 48.16 ± 9.9 g/cm hs-cTnT(-), p=0.798.

No significant differences were observed in native T1 mapping values in the basal segments 1015.64 ms ± 34.95 hs-cTnT(+) vs 1011.71 ms ± 29.86 hs-cTnT(-), p = 0.862 or midventricular segments 1012.26 ms ± 35.18 hs-cTnT(+) vs 1009.54 ms ± 40.26 hs-cTnT(-), p = 0.765. In both cohorts the mean values remained within the normal range.

Although basal T2 values differed significantly between groups, with higher values in hs-cTnT-negative patients (49.60 ± 1.8 ms vs. 48.05 ± 3.0 ms, p=0.039), values remained within the established tolerance range in both groups. Thus, the observed difference is unlikely to represent a clinically meaningful difference. Females predominated within the troponin-negative cohort.

Significantly more patients in the hs-cTnT(+) group showed Groh-positive ECG-abnormalities than in the hs-cTnT(-) group: hs-cTnT(+): 12/34 (34%) patients vs 16 (6.3%) patients hs-cTnT(-), p=0.031. No significant differences were found regarding the 24-hour-holter evaluation: hs-cTnT 9/34 (26.5%) hs-cTnT(+) vs hs-cTnT (-) 2/16 (12,5%), p=0.188. For details refer to table 1.

**Table 1.** CMR and ECG parameters in patients with and without increased high sensitivity cardiac TnT(hs-cTnT) values.

|  | Patients with normal hs-cTnT<br>N=16 | Patients with increased hs-cTnT<br>N=34 | p-value |
|---|---|---|---|
| Male (N, %) | 6 (37,5) | 23 (67,6) |  |
| LV-EF *(%* ± SD*)* | 61.86 ±3.9 | 58.49 ± 6.9 | 0.110 |
| LV-EDV-I *(ml/m<sup>2</sup>* ± SD*)* | 76.41 ± 12.7 | 79.26 ± 16.27 | 0.616 |
| LV-EDV-I *(ml/cm* ± SD*)* | 85.69 ± 19.6 | 84.04 ± 20.51 | 0.915 |
| LV-Mass-I *gl/m<sup>2</sup>* ± SD*)* | 43.20 ±7.3 | 45.16 ± 9.8 | 0.536 |
| LV-Mass-I *(g/cm* ± SD*)* | 48.16± 9.9 | 48.11 ± 12.96 | 0.798 |
| RV-EF *(%* ± SD*)* | 56.85 ± 5.6 | 55.80 ± 5.9 | 0.486 |
| RV-EDV-I *(ml/m<sup>2</sup>* ± SD*)* | 83.49 ± 15.6 | 82.75 ± 18.91 | 0.719 |
| LA-I(ml/*m<sup>2</sup>* ± SD*)* | 35.11 ± 11.7 | 30.14 ± 11.49 | 0.205 |
| RA (*cm<sup>2</sup>* ± SD*)* | 21.14 ± 4.9 | 21.59 ± 5.9 | 0.803 |
| T2 basal (*ms* ± SD) | 49.60 ± 1.8 | 48.05 ± 3.0 | **0.039** |
| T2 mid (*ms* ± SD) | 49.61 ± 1.5 | 48.63 ± 3.0 | 0.098 |
| T2 global (*ms* ± SD) | 49.96 ± 1.6 | 48.81 ± 3.1 | 0.071 |
| T1 native basal (*ms* ± SD) | 1011.71 ± 29.86 | 1015.64 ± 34.95 | 0.861 |
| T1 native mid (*ms* ± SD) | 1009.54 ± 40.26 | 1012.26 ± 35.18 | 0.765 |
| T1 native global (*ms* ± SD) | 1006.66 ± 37.06 | 1009.84 ± 33.80 | 0.707 |
| GLS (*%* ± SD) | -17.62 ± 2.2 | -16,22 ± 3.0 | **0.034** |
| GRS (*%* ± SD) | 26.81 ± 5.8 | 23.27 ± 5.9 | 0.051 |
| GCS (*%* ± SD) | -16.37 ± 2.5 | -14.92 ± 2.4 | **0.036** |
| GRVS (*%* ± SD) | -23.97 ± 2.5 | -23.09 ± 3.8 | 0.603 |
| Focal fibrosis (N, %) | 2 (12.5) | 17 (50) | **0.004** |
| Fat infiltration (N, %) | 4 (25.0) | 7 (20.6) | 0.828 |
| Holter Arrhythmias (N, %) | 2 (12.5) | 9 (26.5) | 0.188 |
| ECG-changes (N, %) | 1 (6.3) | 12 (35.3) | **0.031** |

hs-cTnT, high-sensitivity troponin T; LV, left ventricle; RV, right ventricle; EF, ejection fraction; EDV-I, end-diastolic volume index; LA, left atrium; RA, right atrium; mid, midventricular; GLS, global longitudinal strain; GRS, global radial strain; GCS, global circumferential strain; GRVS, global right ventricle strain, ECG, electrocardiogram; SD, standard deviation. Significant p-values (p ≤ 0.05) are marked in bold.

### Sex related differences in CMR findings

In the subgroup analysis, sex-related differences were observed across the analyzed parameters.

Focal fibrosis was more prevalent in males: 14/29, 48% vs females: 5/21, 23.8%, (p = 0.023). The male patients also showed higher hs-cTnT levels: 41.17 ± 32.23 (male) vs 23.29 ± 26.16 (female), p = 0.013 and a higher myocardial mass index: 51.91 ml/cm ± 12.61 (male) vs 43.06 ml/cm ± 8.9 (female), p = 0.017, suggesting more pronounced structural myocardial involvement and associated biochemical alterations. Three of the four patients with elevated hs-cTnI were male.

In contrast, females demonstrated higher native T1 mapping values in both the basal 1025.26 ms ± 26.58 (female) vs 1005.89 ms ± 36.00, (male) (p = 0.016) and midventricular segments 1030.36 ms ± 33.47 (female) vs 997.20 ms ± 31.76, (male) (p = 0.002), as well as elevated T2 mapping values in the basal 49.39 ms ± 2.8 (female) vs 47.78 ms ± 2.6 (male), (p = 0.048) and midventricular segments 50.08 ms ± 2.6 (female) vs 47.98 ms ± 2.4 (male), (p = 0.008) -see Figure 1. However, all values remained within the normal range. For detailed values see Table 2.

**Figure 1.**
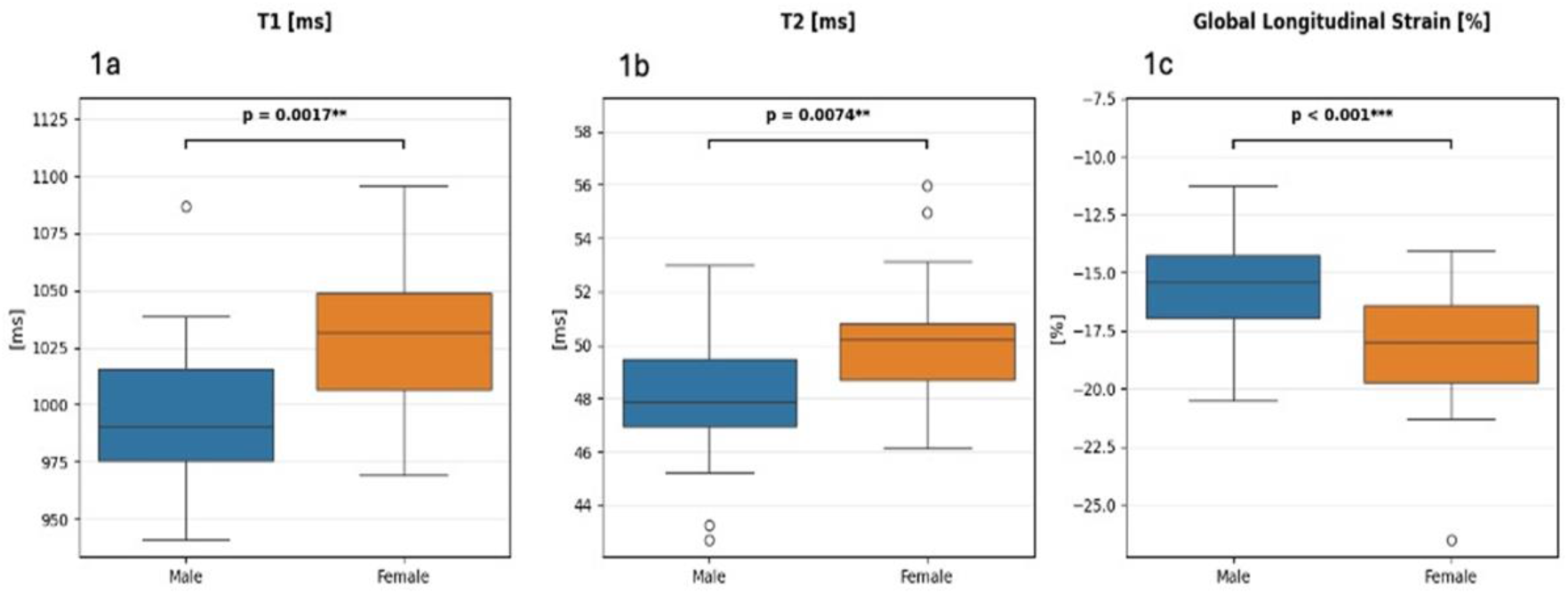
Boxplots showing differences between male and female patients with regard to 1a. T1 mapping midventricular; 1b. T2 mapping midventricular; 1c. Global longitudinal strain.

**Table 2.** Sex-related differences in CMR, hs-cTnT values and ECG parameters in patients with muscle dystrophies – LGE segments excluded.

|  | Women<br>N=21 | Men<br>N=29 | p-value |
|---|---|---|---|
| Sex (N, %) | 21 (42.0) | 29 (58.0) | 0.079 |
| hs-cTnT | 23.29 ± 26.16 | 41.17± 32.23 | **0.013** |
| LV-EF *(%* ± SD*)* | 61.67 ±4.9 | 58 ± 6.8 | 0.079 |
| LV-EDV-I *(ml/m<sup>2</sup>* ± SD*)* | 76.52 ± 9.8 | 79.68 ± 18.2 | 0.558 |
| LV-EDV-I *(ml/cm* ± SD*)* | 82.17 ± 16.34 | 86.38 ± 22.5 | 0.565 |
| LV-Mass-I *(ml/m<sup>2</sup>* ± SD*)* | 40.21 ±6.7 | 47.74 ± 9.2 | **0.004** |
| LV-Mass-I *(ml/cm* ± SD*)* | 43.06 ± 8.9 | 51.91 ± 12.61 | **0.017** |
| RV-EF *(%* ± SD*)* | 58.69 ± 6.1 | 54.44 ± 4.9 | **0.005** |
| RV-EDV-I *(ml/m<sup>2</sup>* ± SD*)* | 82.72 ± 10.91 | 88.19 ± 21.30 | 0.828 |
| LA-I(ml/*m<sup>2</sup>* ± SD*)* | 33.99 ± 13.21 | 30.09 ± 10.34 | 0.293 |
| RA (*cm<sup>2</sup>* ± SD*)* | 21.50 ± 4.99 | 21.40 ± 5.6 | 0.930 |
| T2 basal (*ms* ± SD) | 49.39 ± 2.8 | 47.78 ± 2.6 | **0.048** |
| T2 mid (*ms* ± SD) | 50.08 ± 2.6 | 47.98 ± 2.4 | **0.008** |
| T2 global (*ms* ± SD) | 50.42 ± 2.9 | 48.12 ± 2.4 | **0.009** |
| T1 native basal (*ms* ± SD) | 1025.26 ± 26.58 | 1005.89 ± 36.00 | **0.016** |
| T1 native mid (*ms* ± SD) | 1030.36 ± 33.47 | 997.20 ± 31.76 | **0.002** |
| T1 native global (*ms* ± SD) | 1024.92 ± 29.75 | 996.12 ± 32.89 | **0.006** |
| GLS (*%* ± SD) | -18.37 ± 2.9 | -15,64 ± 2.2 | **0.001** |
| GRS (*%* ± SD) | 27.00 ± 6.4 | 22.89 ± 5.3 | 0.059 |
| GCS (*%* ± SD) | -16.18 ± 2.3 | -14.94 ± 2.4 | 0.150 |
| GRVS (*%* ± SD) | -23.43 ± 4.2 | -23.39 ± 3.0 | 0.856 |
| Focal fibrosis (N, %) | 5 (23.8) | 14 (48.3) | **0.023** |
| Fat infiltration (N, %) | 4 (19.0) | 7 (24.1) | 0.797 |
| Holter Arrhythmias (N, %) | 6 (28.6) | 5 (17.2) | 0.578 |
| ECG-changes (N, %) | 5 (23.8) | 8 (27.6) | 0.766 |

hs-cTnT, high-sensitivity troponin T; LV, left ventricle; RV, right ventricle; EF, ejection fraction; EDV-I, end-diastolic volume index; LA, left atrium; RA, right atrium; mid, midventricular; GLS, global longitudinal strain; GRS, global radial strain; GCS, global circumferential strain; GRVS, global right ventricle strain, ECG, electrocardiogram; SD, standard deviation. Significant p-values (p ≤ 0.05) are marked in bold.

### Patients with increased Troponin-I only and cardiac abnormalities

Only four patients (4/50; 8.0%) presented with elevated hs-cTnI. Three of them were males and all four had concomitantly increased hs-cTnT values.

Quantitative LGE assessment demonstrated a greater LGE burden and more extensive focal myocardial fibrosis in men (male patient 1: 15.53g/18,3% of myocardium; male patient 2: 16.25g/25,5%; male patient 3: 8g/8.9%; female patient: 2,05/5,8%); accompanied by impaired left ventricular systolic function in 2 of 4 (50%) individuals. See figure 2 and 3.

**Figure 2.**
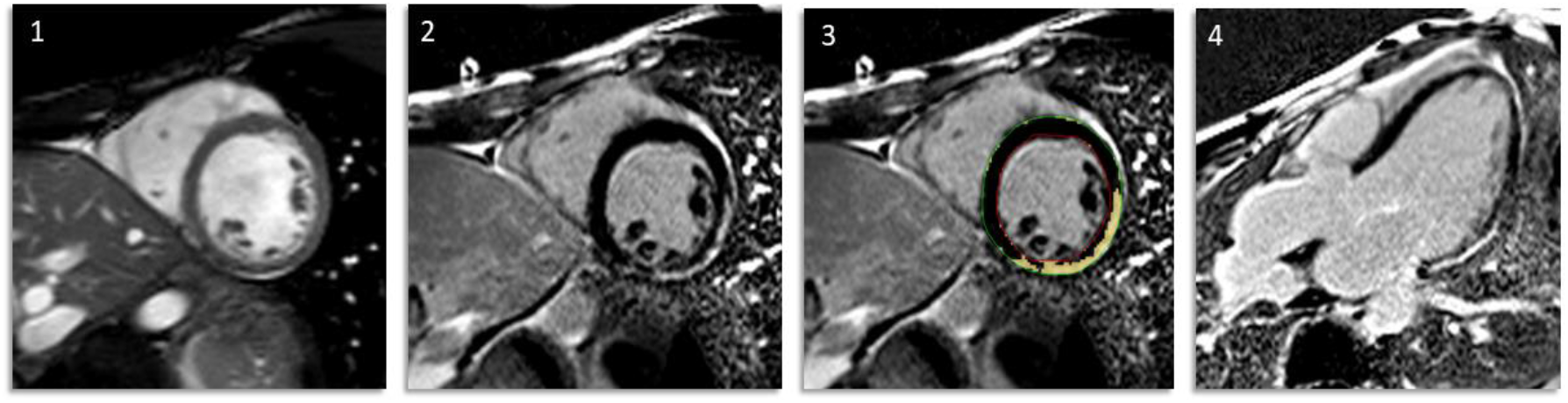
Representative cardiovascular magnetic resonance findings in young patient with Becker muscular dystrophy (BMD). The patient presented with elevated cardiac troponin I (cTnI) and troponin T (cTnT) levels and mildly reduced left ventricular systolic function (LVEF, 50%). (1) Short-axis cine image. (2) Extensive myocardial fibrosis detected by late gadolinium enhancement (LGE) in the left ventricular wall at the corresponding short-axis level. (3) Quantitative LGE assessment demonstrating the extent of myocardial fibrosis-15.53g/18,3% of myocardium. (4) Focal myocardial fibrosis detected by LGE in the three-chamber vie

**Figure 3.**
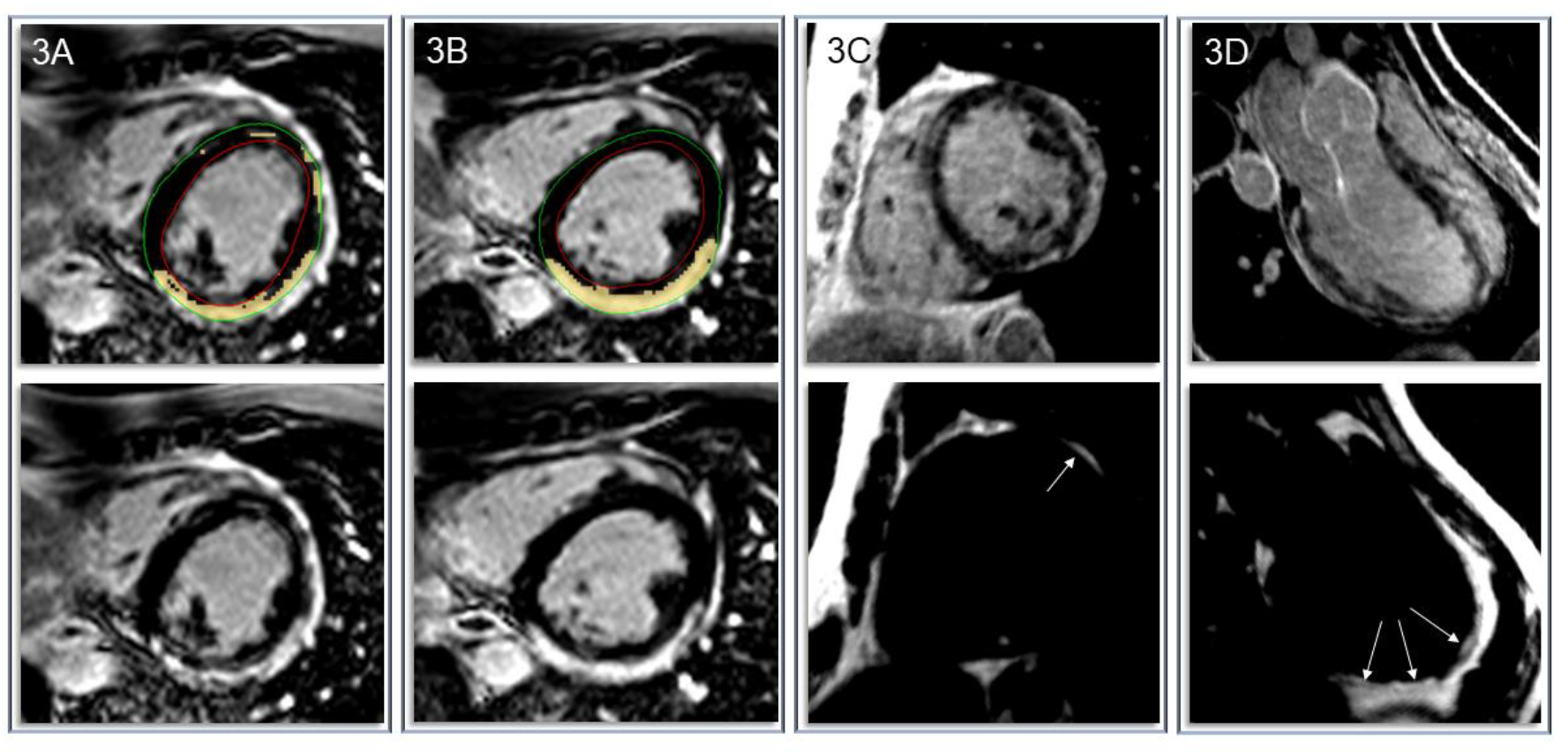
Young patient with limb-girdle muscular dystrophy, increased troponin I and T levels values and significant functional (LVEF 42%) and morphological changes of the heart. Two short-axis images (3A and 3B) showing extensive myocardial fibrosis detected by late gadolinium enhancement (LGE), with corresponding quantitative LGE assessment demonstrating the extent of myocardial fibrosis (16.25 g; 25.5% of the myocardium). The in-phase contrast images reveal fibro-fatty replacement of the LV wall on SAX (3C) and 3CV (3D). The 3D whole-heart technique enables differentiation between fat deposits white arrow) and focal fibrosis and allows precise quantification of LGE without overestimation.

Segmental elevations in T1 and T2 mapping values beyond the established reference range were observed exclusively in males and were also present in segments adjacent to those excluded from analysis because of focal fibrosis.

## Discussion

This study provides novel insights into the clinical interpretation of high-sensitivity troponin T and I elevations in patients with muscular dystrophy (MD).

1. Hs-cTnT elevation in MD patients is common, whereas hs-cTnI is not.
2. Sex-difference on troponin T and I levels are associated with structural and functional cardiac remodeling, with males demonstrating more adverse cardiac phenotype than females. Troponin I appear to be more strongly associated with the observed changes.
3. Female patients had higher native T1 and T2 mapping values; but all remained within pre-defined tolerance ranges, suggesting limited clinical significance but highlighting potential sex-related differences.

In some MD, such as Duchenne MD (DMD) and Becker MD (BMD), cardiac involvement is well known ^27,28^. Focal fibrosis may occur in up to 90% of DMD and BMD patients, leading to heart failure and sudden cardiac death (SCD) in some cases. Myocardial fibrosis detected by CMR enables the prediction of cardiac events also for other cardiovascular diseases ^29,30^. It was shown, that also the detection of diffuse fibrosis using parametric mapping techniques, can be interpreted as a negative prognostic factor independent of reduced LV-EF in MD patients ^31–34^. However, in these patients, it is still not clear that a chronic increase of hs-cTnT can be relied on as a reasonable surrogate marker given it can also be expressed in skeletal muscle.

Regarding the roles of the two troponins isoforms, the available literature provides conflicting evidence. On the one hand, hs-cTnI, which is less frequently elevated in various conditions associated with non-ischemic myocardial injury, has been shown to be less sensitive than hs-cTnT for the detection of these abnormalities ^35,36^. On the other hand, Myhre et al. in a large cohort of older adults, demonstrated that although elevated hs-cTnI levels were less prevalent, higher hs-cTnI, but not hs-cTnT concentrations, were independently associated with greater deterioration in left ventricular function over approximately 7 years ^37^.

This relatively lack of sensitivity for some non-ischemic cardiac abnormalities has also recently been reported with immune checkpoint inhibitor myocarditis as well ^12^. The reasons for these discrepancies have not yet been elucidated. Furthermore, troponin concentrations should be interpreted in the context of the specific assay used, as reference limits vary across manufactures and platforms. The corresponding reference limits may differ substantially depending on the analytical method and therefore should not be regarded universally applicable across laboratories ^38–40^.

In our cohort, all four patients with increased hs-cTnI also exhibited elevated hs-cTnT. These patients demonstrated more extensive focal fibrosis, which correlated with reduced LVEF and an increased arrhythmic burden. Most individuals with combined troponin elevations were male.

CMR is able to provide detailed information on myocardial tissue characteristics. Therefore, it has the ability to differentiate between different causes of troponin elevation: T1-mapping techniques allow for the detection of diffuse fibrotic processes, before focal microscopical myocardial changes can be found. T2-mapping techniques allow for the detection of non-invasive myocardial edema in acute viral myocarditis, acute infarction or active inflammation in sarcoidosis ^41–43^. LGE techniques have become the reference standard for the detection of scar and fibrosis in myocardial infarction and other non-ischemic conditions ^29,44,45^.

Miller et al. reported interesting findings demonstrating that an initial CMR-based diagnostic strategy in patients presenting with chest pain and mildly elevated troponin levels reduced the need for invasive coronary angiography without compromising clinical outcomes, highlighting the value of a multimodal approach in the evaluation of elevated cardiac troponin concentrations^46^. Similarly, Giusca et al. presented that elevated cTnI levels during longitudinal follow-up were associated with myocardial injury and changes in CMR-derived parameters in patients undergoing cancer therapy^47^.

In our study, elevated hs-cTnT levels were a frequent finding and were observed predominantly in male patients, who demonstrated a higher prevalence of focal fibrosis. In contrast, hs-cTnI elevation was uncommon. Despite this limited sample size, we observed more pronounced and extensive focal myocardial fibrosis in these patients, accompanied by impaired left ventricular systolic function and elevated T1 and T2 mapping values. No consistent pattern of segmental involvement was observed; however, elevated values were also frequently observed in segments adjacent to those excluded due to fibrosis.

Currently, to the best of our knowledge, there are no studies on the prognosis of patients with MD in relation to elevated troponins, however some data has already demonstrated a difference in prognosis in skeletal muscle disease entities such as Pompe’s disease and other cardiac pathologies, depending on elevated troponin’s subtype ^11^. Thus, whether to intensify therapy given elevated hs-cTnI levels remains unclear. In addition, there is a paucity of data with regard to the efficacy of any therapy based on hscTn data.

Bukkapatnam et al. studied 104 patients with a diagnosis of supraventricular tachycardia of whom 48% presented with elevated TnT-levels^48^. In patients with MD, sinus tachycardia was the most common arrhythmia. Atrial arrhythmias including atrial fibrillation and atrial flutter often occurred in the setting of respiratory dysfunction or progressive myocardial changes ^49^. In our cohort, patients with elevated hs-cTnT often presented with positive ECG-criteria.

The importance of sex differences in cardiology is increasingly being recognized, with implications for the interpretation of reference values and the understanding of disease susceptibility. Sex has been identified as an important determinant of several CMR-derived parameters, including native T1 and T2 mapping values, with consistently higher values reported in women compared to men ^50^.

In our cohort, significant sex-specific differences were observed in both CMR parameters and biomarkers: Elevations of hs-cTnT and hs-cTnI were predominantly observed in men and were associated with a greater burden of focal myocardial fibrosis, impaired myocardial deformation, and more frequent ECG abnormalities. Women on the other hand, consistently demonstrated higher native T1 and T2 mapping values. However, these higher T1 and T2 values remained within established reference ranges and should thus be interpreted with caution as they may reflect physiological sex-specific variations rather than disease-related myocardial alterations.

In high-risk populations – such as individuals with restricted mobility due to muscular disorders, post-stroke patients, or polyneuropathy and impaired pain perception - clinical evaluation is often limited. In these patients, key symptoms such as pain or exercise intolerance may be absent or under-recognized in the patients’ clinical presentation. In addition, elderly patients and those with coexisting pulmonary diseases could be diagnostically challenging.

This is also illustrated by our cohort, in which none of the patients reported chest pain or dyspnea, despite the presence of clinically significant myocardial alterations. Further analyses may provide additional prognostic insight into myocardial abnormalities in patients with MD. This could be relevant for potential future clinical utility of high-sensitivity troponins for risk prediction and stratification in patients with MD and chronically elevated troponin levels. Both troponins may serve as a first-line screening tool for myocardial injury, guiding subsequent CMR to characterize the underlying pathology.

## Study strengths and limitations

In contrast to previous studies that found elevated hs-cTnT and hs-cTnI levels in patients with MD, our study cohort also underwent a comprehensive cardiac evaluation, including deep phenotyping applying CMR, 12-lead ECG, and 24-hour-holter monitoring.

The major limitation of this study is the small cohort size that was recruited at a single center due to the rarity of the disease. Long-term follow-up data is currently missing.

## Conclusion

In patients with muscular dystrophies, chronic troponin elevation should not be regarded solely as a consequence of skeletal muscle disease. To our knowledge, this is the first study to report an association between both troponins and more adverse cardiac phenotype on CMR. The predominance of structural myocardial abnormalities and troponin elevation in men, together with higher but physiologically ranged mapping values in women, emphasizes the importance of sex-specific interpretation of both biomarkers and CMR findings.

These findings support an integrated biomarker approach to cardiac assessment in muscular dystrophies, in which troponin abnormalities may serve as a trigger for comprehensive CMR phenotyping rather than being interpreted in isolation.

## Acknowledgements

We gratefully acknowledge the support of the Deutsche Gesellschaft für Muskelkranke e.V. (DGM), whose award - Ulrich-Brodeßer-FSHD-Preis - has contributed to and supported our research.

We thank the whole CMR Working Group, led by JSM, including the technicians, study nurses, doctoral researchers, and other team members, for their invaluable support and contribution to this project.

## Declarations

No AI tools were used in study design, data collection, statistical analysis, or interpretation of results. The authors take full responsibility for the content.

All data presented in this manuscript are original, and no third-party material requiring permission has been used.

## CRediT

Edyta Blaszczyk (Conceptualization: Supporting, Data curation: Lead, Formal analysis: Lead, Investigation: Lead, Methodology: Equal, Project administration: Supporting, Software: Lead, Supervision: Supporting, Validation: Lead, Visualization: Lead, Writing – original draft: Equal), Jan Gröschel (Writing – original draft: Supporting), Richard Hickstein (Formal analysis: Supporting, Methodology: Supporting, Writing – original draft: Supporting), Leonhard Grassow (Methodology: Supporting, Software: Supporting, Writing – original draft: Supporting), Johanna Kuhnt (Data curation: Supporting, Writing – original draft: Supporting), Darian Steven Viezzer (Software: Supporting, Writing – original draft: Supporting), Halil Noyan (Software: Supporting, Writing – original draft: Supporting), Josephine Kermer ( Formal analysis: Supporting, Software: Supporting, Writing – original draft: Supporting, Karl Kunze (Software: Supporting, Writing – original draft: Supporting), Michaela Schmidt (Software: Supporting, Writing – original draft: Supporting),

Allan S Jaffe (Conceptualization: Supporting, Methodology: Supporting, Writing – original draft: Supporting and Jeanette Schulz-Menger (Conceptualization: Lead, Funding acquisition: Lead, Methodology: Equal, Project administration: Lead, Resources: Lead, Supervision: Lead, Writing – original draft: Equal.

## Data Availability

The data that support the findings of this study are available from the corresponding author upon reasonable request.

## Ethical Approval

In compliance with the Declaration of Helsinki, all the participants signed a written informed consent for enrolment in local research registries, approved by the local Institutional Review Boards.

## Pre-registered Clinical Trial Number

Charité Central Study Registry - study number 3000339.

